# Diagnostic Accuracy of Tongue Swab Testing Using the MiniDock MTB and Xpert MTB/RIF Ultra Assays for Tuberculosis Detection Among Outpatients in Indonesia

**DOI:** 10.64898/2026.12.02.26369533

**Authors:** Sri Hartati, Raspati C. Koesoemadinata, Katrina J. Sharples, Susan M. McAllister, Lidya Chaidir, Dyshelly N. Pascapurnama, Sri D.P.K. Sukoco, Jakko van Ingen, Stephen M. Graham, Reinout van Crevel, Philip C. Hill, Bachti Alisjahbana

## Abstract

**Background:** Nearly a quarter of presumptive tuberculosis (TB) cases are unable to produce sputum. We evaluated the MiniDock MTB and Xpert MTB/RIF Ultra (Xpert) molecular platforms for TB diagnosis using tongue swab specimens.

**Methods:** We enrolled consecutive individuals aged ≥15 years with presumptive TB at healthcare facilities in Bandung, Indonesia, from February 2025 to May 2026. We evaluated the diagnostic accuracy of MiniDock MTB and Xpert using tongue swab specimens against microbiological (liquid culture) and composite reference standard (CRS), including liquid culture, Xpert on sputum, and chest X-ray.

**Results:** Of the 518 eligible, 70 were culture-positive. Tongue swab MiniDock MTB and Xpert results were available for 430 and 434 participants, respectively. MiniDock MTB sensitivity was 79.2% (42/53; 95% CI 66.5 to 88.0) against liquid culture and 41.1% (46/112; 95% CI 32.4 to 50.3) against CRS, while for Xpert the sensitivity was 51.7 (30/58; 95% CI 39.2 to 64.1) and 30.1% (31/103; 95% CI 22.1 to 39.5). MiniDock MTB had 17.4% higher sensitivity than Xpert on tongue swab (95% CI 4.3 to 30.5; p=0.005). Specificity exceeded 98% for both tests across reference standards. Sensitivity of MiniDock MTB decreased with sputum Xpert, with lower mycobacterial burden for both tests (p for trend <0.001).

**Conclusion:** MiniDock MTB on tongue swab exceeded the WHO minimum standard for a near-point-of-care TB test in adults. It had reduced sensitivity in lower Xpert semi-quantitative results. MiniDock MTB on tongue swab has promise for decentralised TB diagnostics in low-resource settings, especially when sputum is unavailable.

## INTRODUCTION

In 2024, an estimated 10.7 million people developed tuberculosis (TB) globally, yet 2.4 million were not diagnosed or notified. Two-thirds of this global gap occurs in only ten countries, all classified by the World Health Organisation (WHO) as high TB burden countries,^1^ highlighting the importance of improving access to TB testing. Since WHO endorsed it in 2010, Cepheid Xpert MTB/RIF Ultra (Xpert), a low-complexity automated nucleic acid amplification test (NAAT) that detects DNA of *Mycobacterium tuberculosis* (MTB) complex bacteria in sputum, has provided more sensitive and rapid bacteriological testing than smear microscopy, ^2^ though with limited use partly due to operational requirements and unequal availability.^1^ Dependence on sputum presents an additional challenge, as nearly a quarter of adults with presumptive TB cannot produce an adequate sputum sample.^4^

Researchers have investigated non-sputum specimens to address specimen-related barriers in TB diagnosis.^5^ Among the potential specimens, tongue swabs have emerged as a promising non-invasive alternative, as MTB DNA is detectable in material collected from the dorsum of the tongue in bacteriologically confirmed TB patients.^7–9^ One of the molecular platforms that use tongue swab specimens is the near point-of-care NAAT (NPOC-NAAT) MiniDock MTB (Guangzhou Pluslife Biotech, China) and Xpert.^10–19^ MiniDock MTB may offer advantages in resource-limited settings due to its low anticipated cost of less than US$180 per device and less than US$4 per test. However, there are no published data on its accuracy from Indonesia, despite the country having the second-highest number of incident TB cases and the largest TB detection and notification gap worldwide.^1^

In this study, we assessed and compared the accuracy of the MiniDock MTB and Xpert tests on tongue swab samples from symptomatic presumptive TB patients aged ≥15 years, using microbiological and composite reference standards, and examined whether their accuracy met the thresholds specified in the 2024 WHO target product profile (TPP).^20^ We also assessed agreement with Xpert on sputum and whether the results varied by bacillary burden, gender, or healthcare setting.

## METHODS

### Study design

We conducted a prospective study in Bandung City, Indonesia, enrolling consecutive individuals aged ≥15 years with symptoms suggestive of pulmonary TB from Dr H. A. Rotinsulu Lung Hospital (secondary-level hospital), Dr H. A. Rotinsulu specialist lung clinic, plus 15 Community Health Centres (CHCs) that send sputum for Xpert testing to the hospital or lung clinic. Prospective individuals had a cough lasting at least two weeks, together with at least one additional symptom (fever, night sweats, or unintentional weight loss). We excluded individuals who were on TB treatment for more than one week, those who received TB preventive therapy within the previous six months, used antibiotics with anti-TB activity within the past 60 days, had a history of TB within the previous two years, had severe illness, or were unable to provide an adequate sputum specimen.

### Study procedures

We interviewed consenting participants using a structured questionnaire to obtain demographic and clinical information. All were referred for chest X-ray (CXR) that was interpreted independently by a radiologist to inform clinical management. All were asked to provide up to three spontaneous sputum specimens, up to four tongue swabs, and venous blood. The first two sputum samples were tested using Xpert, while the third was used for Mycobacteria Growth Indicator Tube (MGIT) culture. Participants unable to provide an adequate specimen at enrolment were given sputum pots to collect samples within three days. Sputum induction was not performed. A limited number of participants had MiniDock MTB testing on their sputum swab as part of an interlocking study, using methods described previously.^21^ Blood samples were tested for HbA1c and HIV.

Alternative diagnoses in those without TB were identified through medical record review. Data were entered into a Research Electronic Data Capture (REDCap)^22^ database and routinely verified by two researchers.

### Test methods

#### Specimen collection

We collected tongue swabs prior to sputum collection by swabbing the dorsum of the tongue for 30 seconds with a nylon flocked swab (Copan 502CS01) provided as part of the MiniDock MTB kit. Immediately after collection, each swab was placed into a tube, sealed, and placed into a leak-proof bag. The samples were then stored in a cool box with ice (2-8 °C) and transported to the research laboratory for further processing. At the laboratory, the tongue swab was refrigerated (2-8 °C) and was tested in order of arrival within 24 hours.

#### Index tests

##### MiniDock MTB

Tongue swab specimens were placed in a tube containing buffer solution. The specimens were then swirled, lysed for five minutes, and transferred to a reagent card for analysis on the MiniDock MTB platform, following the manufacturer’s instructions for use (IFU). Test results were classified as positive, negative, or invalid/error.

##### Xpert

Tongue swab specimens were treated with Sample Reagent (SR): Phosphate-Buffered Saline (PBS) solution, vortexed, and incubated at room temperature for 15 minutes. After incubation, 1.5 mL of PBS solution was added to the Xpert cartridge. The processed sample was then vortexed again and carefully transferred into the cartridge to avoid bubble formation. Samples were subsequently tested using the Xpert assay on the GeneXpert 6-color system within four hours of the sample being placed into the cartridge.

For both index tests, testing was repeated once using the remaining samples if the initial test yielded an invalid or error result.

#### Reference tests

Sputum specimens were processed for Xpert testing at the lung clinic or lung hospital and for Mycobacteria Growth Indicator Tube (MGIT) culture at the lung hospital. Xpert testing was performed by mixing sputum with the sample reagent (2:1) and adding 2.0 mL to the cartridge for analysis. The Xpert assay readout reports the result as invalid, error, MTB not detected (Xpert negative), or MTB detected (Xpert positive). Semi-quantitative results for Xpert positive were reported as trace, very low, low, medium, or high. For patients referred from health facilities outside the study sites with a prior Xpert positive but lacking semi-quantitative results, results were classified as non-trace if reported as MTB detected, Rifampicin resistance (RR) not detected, or MTB detected, RR detected. The result was categorised as trace if reported as MTB detected, RR indeterminate.^23^ For culture, sputum was decontaminated with N-acetyl-L-cysteine/sodium hydroxide and incubated using MGIT 960 (BD Microbiology Systems); growth in MGIT was identified as MTB using an MPT64 antigen detection assay. Participants were classified as culture-positive if MTB was identified. When the initial culture was contaminated or yielded non-tuberculous mycobacteria (NTM), a second culture was performed on the remaining decontaminated sample to determine the final classification. Contaminated cultures and cultures yielding NTM were considered to have no positive MTB result.

The index tests were conducted by laboratory personnel blinded to clinical data and the results of the reference test.

### Statistical analysis

To estimate the diagnostic accuracy of the index tests, the protocol prespecified three reference standards: (1) a microbiological reference standard (MRS) based on culture or Xpert on sputum, (2) an extended MRS (EMRS) based on culture, Xpert or additional clinically indicated testing (any additional mycobacterial culture or Xpert from other respiratory and/ or non-respiratory samples), and (3) a composite reference standard (CRS). Before analysis, these definitions were modified to better align with the WHO TPP for TB diagnostics.^20^

The modified reference standards used were: i) Strict MRS (SMRS), defined TB-positive as MTB culture-positive, and otherwise TB-negative; ii) EMRS, defined TB-positive as MTB culture-positive or Xpert-positive, otherwise TB-negative; iii) CRS, defined TB-positive as either Definite or Probable TB, and otherwise TB-negative. In the sensitivity analysis, TB-positive cases included Definite, Probable and Possible TB. To derive the CRS, patients were classified as: a) Definite TB: Microbiological confirmation obtained (MTB confirmed in culture, or Xpert – excluding trace), b) Probable TB: Microbiological confirmation not obtained, but CXR suggestive of active TB and initiation of TB treatment; including Xpert positive trace, c) Possible TB: Microbiological confirmation not obtained, but either CXR suggestive of active TB or initiation of TB treatment, d) Not TB: Negative on at least one of culture, Xpert, and CXR, with others not done, no TB treatment (Figure 1 and Supplementary Table S1). We presented proportions (sensitivity and specificity) with 95% confidence intervals (CIs) calculated using Wilson’s score method. Differences in proportions was compared using McNemar’s test and 95% CI.

**Figure 1.**
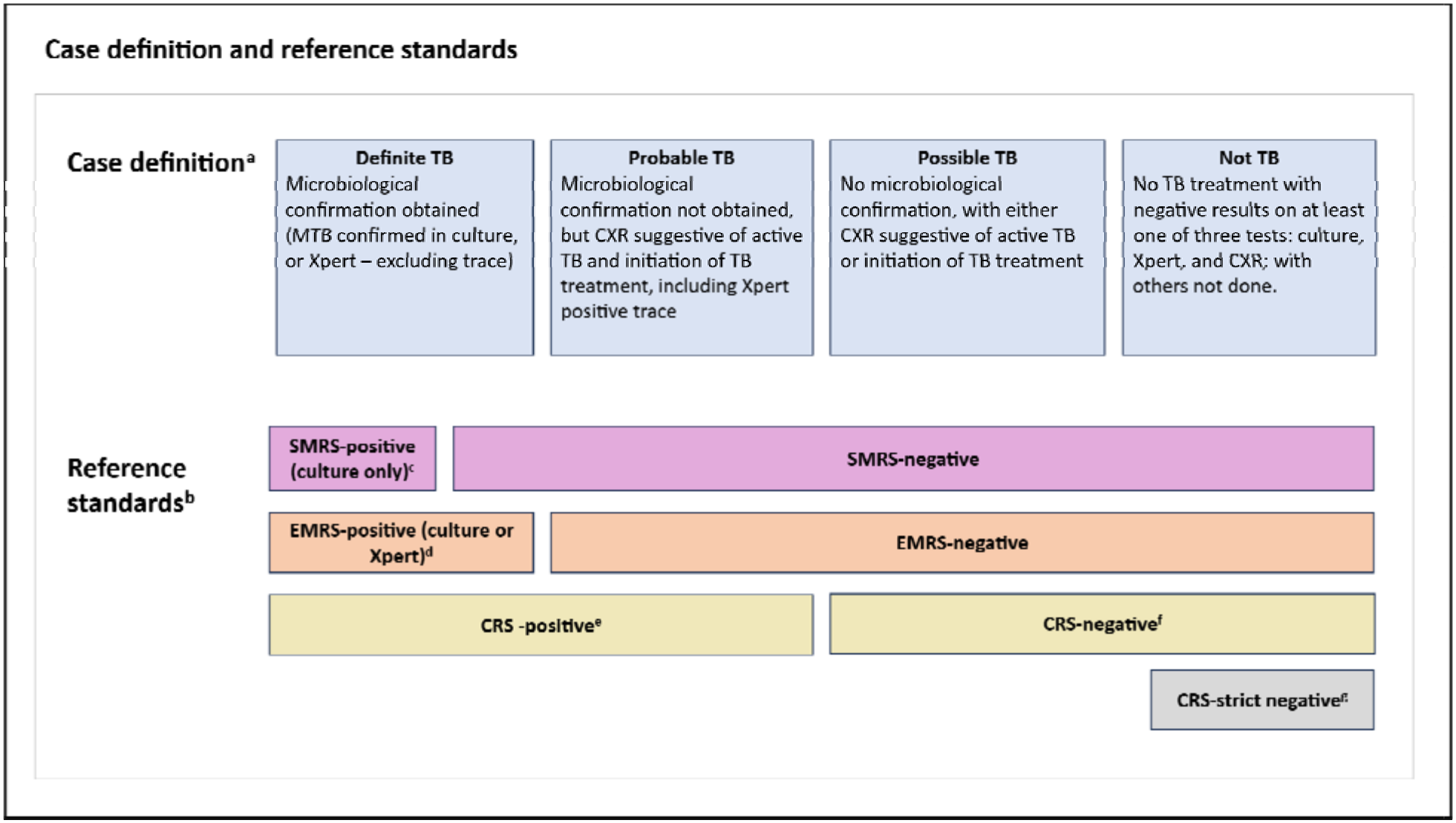
Clinical case definitions and reference standards for participants. ^a^As per Table S1; ^b^Reference standards as per supplementary Table S1; ^c^SMRS = Strict microbiological reference standard; ^d^EMRS = Extended microbiological reference standard. In the sensitivity analysis, TB-positive also included Xpert trace-positive; ^e^CRS = Composite reference standard, defined TB-positive as either Definite or Probable TB. In the sensitivity analysis, TB-positive cases included Definite, Probable and Possible; ^f^Those who are not positive according to CRS; ^g^Not treated for TB and had negative results on at least two of three tests: culture, Xpert, and CXR.

Agreement between the tongue swab index tests and Xpert on sputum was assessed both excluding and including trace results. Secondary analyses assessed agreement stratified by (i) bacillary burden, using the semi-quantitative categories of Xpert on sputum, (ii) sex, and (iii) study site. Agreement was assessed as (i) the proportion of Xpert-positives on sputum who were index test-positive (positive percent agreement [PPA]), (ii) the proportion of Xpert-negatives on sputum who were index test-negative (negative percent agreement [NPA]) and (iii) the overall agreement, with 95% CIs (Wilson’s score). Differences in PPA and NPA across subgroup levels were compared using the Chi-square test of association for sex and study site, and for trend for Xpert semi-quantitative results. P-values less than

0.05 were considered significant. Level of agreement was evaluated using Cohen’s Kappa coefficient (K) and 95% CI. Xpert-positive on sputum but lacking semi-quantitative categories were classified as trace or non-trace according to their Xpert readout (as defined in the Methods). Non-trace results were then included in the primary analysis but excluded from stratified analyses by bacillary burden. Invalid/error results were excluded from agreement and diagnostic accuracy analysis.

### Sample size

Test sensitivity estimation was the primary factor informing our sample size calculation. We expected sensitivity to be 70%-80% for POC and NPOC molecular diagnostics, and at least 80% for swab samples on low-complexity NAATs. We aimed to enrol approximately 600 participants with presumptive pulmonary TB per index test, including 180 children, based on a 5% margin of error (half the width of a 95% CI) around the sensitivity estimate and a TB prevalence of 15%. This calculation was based on participants of all ages. However, the present analysis includes only individuals aged ≥15 years. Sample size calculation was performed using Stata version 17. Data were analysed using Stata 18.0 (StataCorp LLC, College Station, TX, USA)^24^ and R 4.5.0 (R Foundation, Vienna).^25^ This study was reported in accordance with the Standards for Reporting of Diagnostic Accuracy Studies (STARD) guidelines (Supplemental Table S7).^26^

### Ethics

The study protocol was approved by the Health Research Ethics Committee of Universitas Padjadjaran (Ref. No. 616/UN6.KEP/EC/2024). Written informed consent was obtained from all adult participants (≥18 years) and from the parents or legal guardians of participants aged <18 years. Assent was obtained from the children aged ≥15 years.

## RESULTS

We screened 758 participants attending the healthcare facilities between February 2025 and May 2026. Of the 529 who were eligible, 518 consented (Figure 2). Due to intermittent reagent stockouts, 88 people were not tested by MiniDock MTB, and 84 people were not tested by Xpert. Almost half of the consenting participants were male (252; 48.6%) with a median age of 47 years (Table 1). A total of 30 participants (5.8%) had diabetes, and 1 (0.2%) had HIV infection. All 518 had culture results available; 70 (13.5%) tested positive. Among 517 who underwent Xpert sputum testing, 81 (15.7%) tested positive for MTB; 56.8% had low, very low, or trace semi-quantitative results. One participant with a readout of MTB detected, Rifampicin resistance (RR) not detected, but who did not record a semi-quantitative result, was further classified as non-trace for analysis purposes.^23^ Overall, 77 (14.9%) were classified as Definite TB (Table 1, Supplemental Table S1). Demographic and clinical characteristics were similar across the participant subsets included in each test evaluation (Supplemental Table S2).

**Table 1.** Demographic and clinical characteristics of study participants, stratified by sites.

| Characteristics | Total<br>(N=518) | Lung hospital<br>(N=17) | Lung clinic<br>(N=199) | Community Health Centres (N=302) |
|---|---|---|---|---|
| Male | 252 (48.6) | 9 (52.9) | 93 (46.7) | 150 (49.7) |
| Median age (IQR) | 47 (27 – 60) | 25 (22 – 33) | 51 (30 – 63) | 46 (27 – 59) |
| Underweight | 151 (29.1) | 5 (29.4) | 54 (26.6) | 93 (30.8) |
| HIV positive<sup>a</sup> | 1 (0.2) | 0 (0.0) | 1 (0.5) | 0 (0.0) |
| Diabetes<sup>b</sup> | 30 (5.8) | 4 (23.5) | 11 (5.5) | 15 (5.0) |
| Smoking | 170 (32.8) | 4 (23.5) | 60 (30.1) | 106 (35.1) |
| Prior TB (≥2 years ago) | 114 (22.0) | 2 (11.8) | 72 (36.2) | 40 (13.2) |
| X-ray suggestive of active TB | 182 (35.1) | 8 (47.1) | 83 (41.7) | 91 (30.1) |
| Sputum Xpert done<sup>c</sup> | 517 (99.8) | 17 (100) | 199 (100) | 301 (99.7) |
| Sputum Xpert positive (n=81) |  |  |  |  |
| Trace | 10 (12.4) | 0 (0.0) | 3 (10.7) | 7 (14.6) |
| Very low | 9 (11.1) | 1 (20.0) | 3 (10.7) | 5 (10.4) |
| Low | 27 (33.3) | 3 (60.0) | 10 (35.7) | 14 (29.2) |
| Medium | 17 (21.0) | 0 (0.0) | 8 (28.6) | 9 (18.8) |
| High | 17 (21.0) | 1 (20.0) | 4 (14.3) | 12 (25.0) |
| Not recorded<sup>d</sup> | 1 (1.2) | 0 (0.0) | 0 (0.0) | 1 (2.1) |
| Culture done | 518 (100) | 17 (100) | 199 (100) | 302 (100) |
| Culture positive identification (n=70) |  |  |  |  |
| *Mycobacterium tuberculosis* complex | 65 (92.9) | 5 (100) | 23 (92.0) | 37 (92.5) |
| Nontuberculous mycobacteria | 5 (7.1) | 0 (0.0) | 2 (8.0) | 3 (7.5) |
| Treated for TB | 145 (28.0) | 9 (52.9) | 59 (29.6) | 77 (25.5) |
| Case categories<sup>e</sup> |  |  |  |  |
| Definite TB | 77 (14.9) | 6 (35.3) | 26 (13.1) | 45 (14.9) |
| Probable TB | 53 (10.2) | 3 (17.6) | 25 (12.6) | 25 (8.3) |
| Possible TB | 84 (16.2) | 0 (0.0) | 48 (24.1) | 36 (11.9) |
| Not TB | 304 (58.7) | 8 (47.1) | 100 (50.2) | 196 (64.9) |

Abbreviations: IQR, inter-quartile range; TB, tuberculosis. <sup>a</sup>HIV was defined as HIV test positive or a documented history of HIV (self-reported or recorded in medical record); <sup>b</sup>Diabetes was defined as HbA1c ≥6.5% or a documented history of diabetes (self-reported or recorded in medical record); <sup>c</sup>Sputum was collected but insufficient for Xpert in one participant. <sup>d</sup>Xpert testing was done in another facility. <sup>e</sup>Definite TB is defined as microbiological confirmation obtained (MTB confirmed in culture, or Xpert – excluding trace, or BD MAX); Probable TB is defined as microbiological confirmation not obtained, but CXR suggestive of active TB and initiation of TB treatment; including Xpert positive trace; Possible TB is defined as no microbiological confirmation, with either CXR suggestive of active TB or initiation of TB treatment; Not TB is defined as no TB treatment with negative results on at least one of three tests: culture, Xpert, and CXR; with others not done.

**Figure 2.**
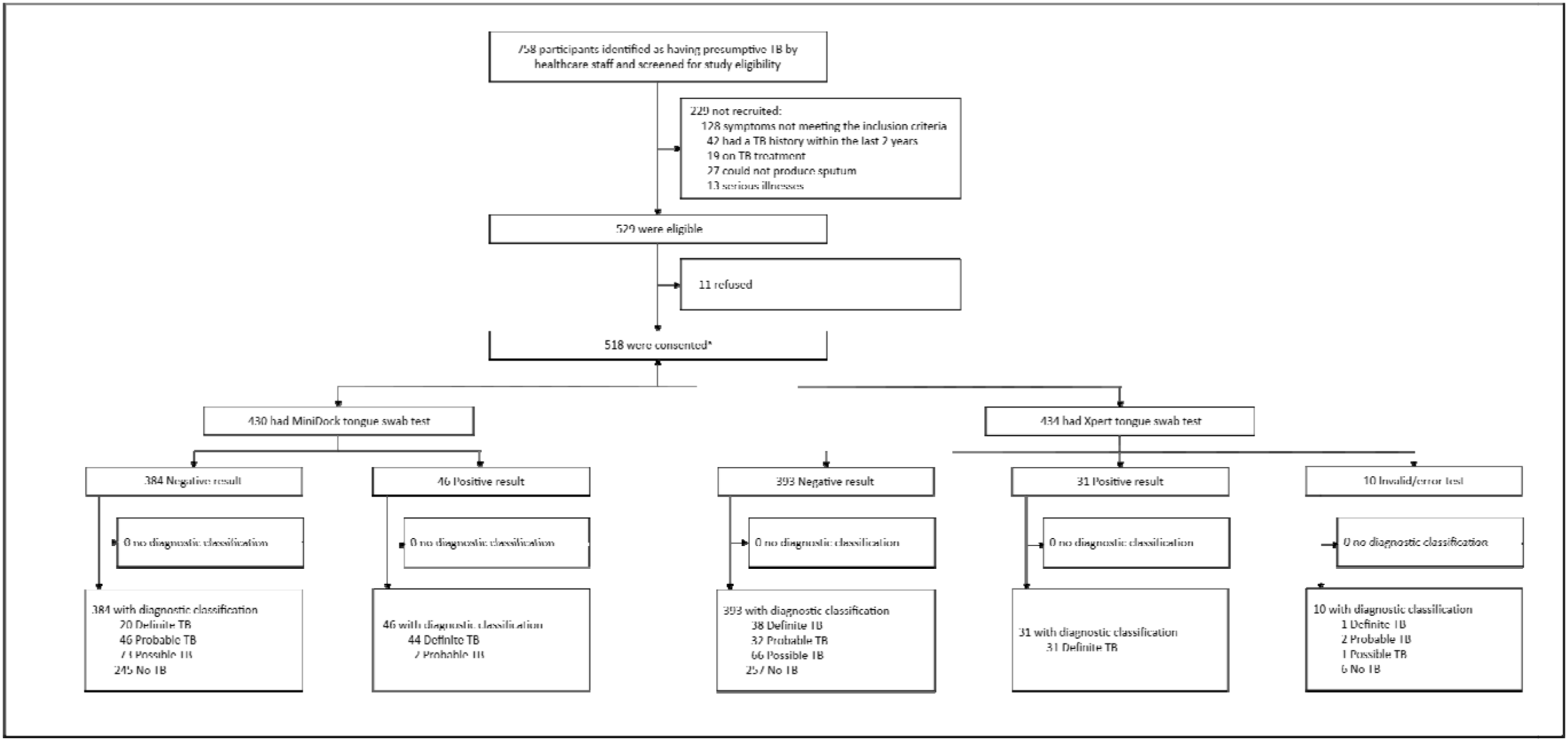
Participant flow diagram. ^a^Of the 518 consented participants, index testing was performed according to kit availability. MiniDock tongue swab testing was conducted in 430 participants between 11 February 2025 and 7 April 2026, while Xpert tongue swab testing was conducted in 434 participants between 11 February 2025 and 4 May 2026. Overall, 346 participants underwent both tests; 88 did not receive MiniDock testing, and 84 did not receive Xpert testing due to kit unavailability. Diagnostic classification definition as per Figure 1.

MiniDock MTB tongue swab had a sensitivity of 79.2% (42/53; 95% CI 66.5 to 88.0) when compared to SMRS (Table 2). Sensitivity was 68.7% (44/64; 95% CI 56.6 to 78.8) and 41.1% (46/112; 95% CI 32.4 to 50.3) against the EMRS and CRS, respectively. When Possible TB was included as TB-positive in the sensitivity analysis, sensitivity decreased to 64.3% and 40.0% for EMRS and CRS, respectively. Specificity ranged from 98.9% (368/372; 95% CI 97.3 to 99.6) with SMRS to 100% (318/318; 95% CI 98.8 to 100) with CRS.

**Table 2.** Diagnostic accuracy of MiniDock and Xpert tongue swab against different reference standards.

|  | MiniDock tongue swab |  |  |  | Xpert tongue swab |  |  |  |
| Reference standard | Sensitivity, % (95% CI) | n/N | Specificity, % (95% CI) | n/N | Sensitivity, % (95% CI) | n/N | Specificity, % (95% CI) | n/N |
|---|---|---|---|---|---|---|---|---|
| Strict MRS | 79.2 (66.5–88.0) | 42/53 | 98.9 (97.3–99.6) | 368/372 | 51.7 (39.2–64.1) | 30/58<sup>a</sup> | 99.7 (98.4–99.9) | 361/362<sup>f</sup> |
| Extended MRS | 68.7 (56.6–78.8) | 44/64 | 99.4 (98.0–99.8) | 364/366 | 44.9 (33.8–56.6) | 31/69<sup>b</sup> | 100 (98.9–100) | 355/355<sup>g</sup> |
| Extended MRS, sensitivity analysis | 64.3 (52.6–74.5) | 45/70 | 99.7 (98.4–99.9) | 359/360 | 43.0 (32.2–54.5) | 31/72<sup>c</sup> | 100 (98.9–100) | 352/352<sup>h</sup> |
| Composite RS | 41.1 (32.4–50.3) | 46/112 | 100 (98.8–100) | 318/318 | 30.7 (22.5–40.2) | 31/101<sup>d</sup> | 100 (98.8–100) | 323/323<sup>i</sup> |
| Composite RS, sensitivity analysis | 40.0 (31.5–49.1) | 46/115 | 100 (98.8–100) | 315/315 | 30.1 (22.1–39.5) | 31/103<sup>e</sup> | 100 (98.8–100) | 321/321<sup>j</sup> |
| Composite RS, strict negative | N/A | N/A | 100 (98.4–100) | 244/244 | N/A | N/A | 100 (98.5–100) | 256/256<sup>k</sup> |

Diagnostic performance assays by reference standard, 95% confidence intervals (Wilson method); n/N indicates the number of true positives or true negatives over the total tested. Reference standards as defined in Figure 1 and supplemental Table S1.
<sup>a</sup>Of 59 culture SMRS-positive, one had an Xpert tongue swab invalid/error result. <sup>b</sup>Of 70 EMRS-positive, one had an Xpert tongue swab invalid/error result. <sup>c</sup>Of 73 EMRS-positive, one had an Xpert tongue swab invalid/error result. <sup>d</sup>Of 104 CRS-positive, three had Xpert tongue swab invalid/error results. <sup>e</sup>Of 106 CRS-positive, three had Xpert tongue swab invalid/error results. <sup>f</sup>Of 371 SMRS-negative, nine had Xpert tongue swab invalid/error results. <sup>g</sup>Of 364 EMRS-negative, nine had Xpert tongue swab invalid/error results. <sup>h</sup>Of 361 EMRS-negative, nine had Xpert tongue swab invalid/error results. <sup>i</sup>Of 330 CRS-negative, seven had Xpert tongue swab invalid/error results. <sup>j</sup>Of 328 EMRS-negative, nine had Xpert tongue swab invalid/error results. <sup>k</sup>Of 262 CRS-strict negative, six had Xpert tongue swab invalid/error results.
Abbreviations: MRS, microbiological reference standard; RS, Reference standard; Strict MRS defined TB-positive as MTB culture-positive, and otherwise TB-negative; Extended MRS, defined TB-positive as MTB culture-positive or Xpert positive (excluding trace), otherwise TB-negative. In the sensitivity analysis, TB-positive also included Xpert trace-positive; Composite RS defined TB-positive as Definite or Probable TB; otherwise, TB-negative. In the sensitivity analysis, TB-positive was defined as Definite, Probable and Possible TB; Composite RS (strict negative) defined TB-negative as not treated for TB and had negative results on at least two of three tests: culture, Xpert, and CXR.

The Xpert tongue swab had a sensitivity of 51.7% (30/58; 95% CI 39.2 to 64.1) against SMRS. Sensitivity was 44.9% (31/69; 95% CI 33.8 to 56.6) and 30.7% (31/101; 95% CI 22.5 to 40.2) against the EMRS and CRS, respectively. When Possible TB was included as TB-positive in the sensitivity analysis, sensitivity decreased to 43.0% and 30.1% for EMRS and CRS, respectively. Specificity ranged from 99.7% (361/362; 95% CI 98.4 to 99.9) with SMRS to 100% (323/323; 95% CI 98.8 to 100) with CRS.

Of the 332 participants with valid results for both MiniDock MTB and Xpert tongue swab tests, against the SMRS, MiniDock MTB had higher sensitivity than Xpert tongue swab (35/46; 76.1% vs 27/46; 58.7%; difference 17.4%; 95% CI 4.3 to 30.5; p=0.0047; McNemar’s test), while specificity was high for both tests (284/286; 99.3% vs 285/286; 99.6%; difference 0.3%; 95% CI −0.6 to 1.4; p=1.000; McNemar’s test). Against the CRS, the sensitivity difference was smaller (difference 11.0%; 95% CI 2.4 to 19.5; p=0.0047; McNemar’s test), while specificity was 100% for both tests (Supplementary Table S3).

PPA with sputum Xpert increased with Xpert semi-quantitative results for both tests (p for trend <0.001). For MiniDock MTB tongue swab, PPA ranged from 66.7% (14/21; 95% CI 45.4 to 82.8) for low to 92.8% (13/14; 95% CI 68.5 to 98.7) for high-positive results (Table 3). For the Xpert tongue swab, the range was 26.1% (6/23; 95% CI 12.5 to 46.5) for low and 81.2% (13/16; 95% CI 57.0 to 93.4) for high-positive results. Participant numbers in the very low and trace categories were small. Among participants who were Xpert-negative on sputum, NPA was 99.7% (360/361; 95% CI 98.4 to 99.9) for MiniDock MTB tongue swab and 100% (353/353; 95% CI 98.9 to 100) for Xpert tongue swab. There was no evidence of differences in PPA or NPA by sex or study site across the tests (Table 3, Supplemental Table S3, Supplemental Table S4).

**Table 3.** Agreement of MiniDock and Xpert tongue swab results with Xpert on sputum results, stratified by sputum Xpert semi-quantitative category^a^.

| Sputum Xpert semi-quantitative results | MiniDock tongue swab, n/N | MiniDock tongue swab agreement, % (95% CI) | Xpert tongue swab, n/N | Xpert tongue swab agreement, % (95% CI) |
|---|---|---|---|---|
| MTB detected | N=67<sup>b</sup> |  | N=70<sup>c</sup> |  |
| High | 13/14 | 92.8 (68.5 – 98.7) | 13/16 | 81.2 (57.0 – 93.4) |
| Medium | 15/16 | 93.7 (71.7 – 98.9) | 11/15 | 73.3 (48.0 – 89.1) |
| Low | 14/21 | 66.7 (45.4 – 82.8) | 6/23 | 26.1 (12.5 – 46.5) |
| Very low | 2/7 | 28.6 (8.2 – 64.1) | 0/9 | 0.0 (0.0 – 29.9) |
| Trace | 1/9 | 11.1 (2.0 – 43.5) | 1/7 | 14.3 (2.6 – 51.3) |
| P for trend |  | <0.001 |  | <0.001 |
| MTB not detected | 360/361 | 99.7 (98.4 – 99.9) | 353/353<sup>d</sup> | 100 (98.9 – 100) |

<sup>a</sup>For the High, Medium, Low, Very Low, and Trace categories, agreement was defined as positive percent agreement with sputum Xpert. For the MTB not detected category, agreement was defined as negative percent agreement. <sup>b</sup>Among 68 participants with a positive sputum Xpert result and a MiniDock tongue swab result, 67 were included in this analysis, one was excluded as the semi-quantitative result was not recorded. <sup>c</sup>Among 71 participants with a positive sputum Xpert result who were tested with Xpert tongue swabs, 70 were included in the analysis; one was excluded as the tongue swab Xpert result was invalid/error. <sup>d</sup>Among 362 participants with negative sputum Xpert result who were tested with Xpert tongue swabs, 353 were included in the analysis; nine were excluded as the tongue swab Xpert result was invalid/error.
Abbreviations: CI, confidence interval.

Twenty-four (5.6%) of the 430 participants tested by MiniDock MTB tongue swab had discordant results with Xpert on sputum: 23 were Xpert-positive but tongue swab MiniDock MTB-negative, of whom 20 had semi-quantitative results of low or lower (Figure 3). One possible TB case was sputum Xpert-negative but tongue swab MiniDock MTB-positive; this participant was sputum culture-negative but had a positive CXR. Of 434 participants tested by Xpert tongue swab, 39 (8.9) were Xpert sputum-positive but Xpert tongue swab-negative, of whom 28 had semi-quantitative results of low or lower. No participant had Xpert sputum-negative but Xpert tongue swab-positive results (Figure 3).

We explored the benefit of MiniDock MTB testing on both sputum and tongue swab in the 93 participants who had sputum Xpert, sputum MiniDock MTB, and MiniDock MTB tongue swab testing (s table). Eleven were sputum Xpert-positive, of whom eight were positive by tongue swab MiniDock MTB and nine by sputum MiniDock MTB. Sputum MiniDock MTB detected two of the three cases missed by tongue swab MiniDock MTB, while tongue swab MiniDock MTB detected one of the two cases missed by sputum MiniDock MTB. Combining both specimen types detected 10 of 11 (90.9%) sputum Xpert-positive cases.

## DISCUSSION

We evaluated the accuracy of MiniDock MTB and Xpert on tongue swabs relative to TB reference standards, and their agreement with Xpert on sputum samples, among individuals with presumptive pulmonary TB in urban clinics in Indonesia. MiniDock MTB on tongue swabs meets the minimum WHO TPP accuracy targets for NPOC, non-sputum-based testing (≥75% sensitivity, ≥98% specificity) when compared to a microbiological reference standard.^20^ While tongue swab specimens tested on Xpert did not meet the sensitivity target, its specificity surpassed the threshold. Overall agreement with Xpert on sputum samples was high for both index tests, but there were limitations in detecting MTB in participants with sputum Xpert semi-quantitative results of low, very low or trace.

The finding that MiniDock MTB tongue swab met the WHO TPP threshold is consistent with results from studies in Cameroon, China, and other multicountry evaluations.^10–13^ Across our study and two prospective multicountry evaluations,^14,15^ Xpert was less sensitive than MiniDock MTB on tongue swab, with sensitivity against culture below the WHO TPP threshold. However, for Xpert testing using a tongue swab, direct comparisons across studies are challenging due to differences in pre-analytical protocols and study design. A study in South Africa in a participant group enriched with low sputum bacillary loads, for example, compared heat-based processing with a diluted SR protocol and reported sensitivities of 42.5% and 52.3%, respectively.^17^ Another evaluation in an enriched study population in South Africa, where they initially recruited presumptive TB patients but then recruited only people with sputum Xpert-confirmed TB, showed a sensitivity of 78.7% against EMRS, in a population in which 35.2% had trace-to-low semi-quantitative results.^18^ A clinic-based study in Uganda, in a consecutively enrolled cohort of presumptive TB patients, of whom 35.7% had trace-to-low semi-quantitative results, reported a sensitivity of 77.8% against Xpert on sputum and 72.4% against EMRS.^16^ In comparison to our study, both studies had fewer participants with semi-quantitative results of low, very low or trace (56.3%).

A tongue swab approach reduces reliance on sputum-based testing. However, the lower PPA, compared to Xpert on sputum, for both index tests among individuals with low bacillary burden, as found in our and other studies,^10,11,13,19^ suggests that their diagnostic performance is reduced in populations in whom paucibacillary disease is more common, including children and individuals identified through active community-based screening.

Therefore, careful consideration of its role in the diagnostic cascade is essential, particularly when interpreting negative results. Given the high observed specificity and the review of those patients with discordant results, our interpretation is that a positive tongue swab result can legitimately lead to rapid initiation of TB treatment, although clinicians must conduct further testing to assess for drug resistance. Using MiniDock MTB upfront could lower overall diagnostics costs by limiting Xpert testing and, hence, offer benefits that will be especially useful in resource-limited settings. For presumptive TB patients who remain symptomatic, one strategy could be to use CXR, where accessible, to inform clinical decision-making. Alternatively, taking additional specimens at the time or upon follow-up, either a repeat specimen of the same type or a different specimen type, as has been done before,^17,27^ may further increase diagnostic yield. An exploratory analysis of a subset of 93 participants in our study showed that sputum MiniDock MTB identified two of three Xpert-positive cases that had tested negative by MiniDock MTB on tongue swab. Although based on small numbers, this suggests that testing sputum with MiniDock MTB could pick up some cases missed by MiniDock MTB on tongue swab. We further speculate that using repeated tongue swab sampling, as shown in previous studies (though with a different assay), may also improve sensitivity by increasing the amount of material sampled.^9,28^ This approach is supported by evidence that repeated tongue swabbing, at least up to a certain number of swabs, does not substantially reduce bacterial biomass.^7^ However, a study using a different assay in a paediatric population showed only a small increase in sensitivity from one to two oral swabs, from 6.9% to 7.2%.^29^ Further studies should assess whether testing a second tongue swab specimen on MiniDock MTB could improve sensitivity and determine the optimal sampling interval. Furthermore, studies could assess whether using MiniDock on sputum on those who can produce sputum, plus tongue swab only in those who cannot, might be the most cost-effective diagnostic testing algorithm.

Our study had several limitations. First, due to the requirement for index tests on sputum to describe sensitivity, we only enrolled people with TB symptoms who could produce sputum. Those unable to produce sputum, especially where this reflects low bacillary loads, may be difficult to detect with tongue swabs. Diagnostic yield studies would be required to assess if this approach yields additional cases in routine use. Second, our consecutive enrollment was interrupted due to reagent shortages, though this was not assessed to introduce systematic bias. Third, we used careful training and attention to timed tongue swab collection for the full 30 seconds. Prior data have shown that shorter tongue swab sampling times may adversely affect sensitivity. Accordingly, in routine implementation, care should be taken to ensure appropriate sampling techniques and duration. Lastly, we enrolled symptomatic individuals only, and the generalizability of these findings to asymptomatic individuals is unknown. Further evaluation is needed in other settings and populations, including asymptomatic individuals.

A key strength of our study is its recognition of the limitations of culture as an overly strict reference standard by including culture, Xpert, CXR, and clinical data. These assessments also provided a more comprehensive basis for informing the future integration of the tests into the TB diagnostic algorithm. We furthermore recruited heavily from primary care settings, making it more relevant to real-world settings in which NPOC TB tests may be used.

## CONCLUSION

MiniDock MTB demonstrated sensitivity exceeding the WHO threshold for a non-sputum-based nPOC TB test in adults, but reduced sensitivity in low-bacillary-burden disease. It could facilitate easier specimen collection and decentralise TB molecular testing in low-resource settings.

## Data Availability

All data produced in the present study are available upon reasonable request to the authors

## ACKNOWLEDGEMENTS

We thank all study participants and their families for their participation. We thank the staff of the Bandung District Health Office, Dr H. A. Rotinsulu Lung Hospital, Dr H. A. Rotinsulu Cibadak Specialist Clinic, and 15 Community Health Centres for their support and participation in the study. We thank Amy Steadman for support with the study monitoring. We also thank Puneet Dewan for providing feedback during manuscript development. MiniDock MTB reagents were donated by Pluslife.

## Data availability statement

Data are available on reasonable request.

## AUTHOR CONTRIBUTIONS

Conceptualisation: RCK, KS, SM, LC, JvI, SG, RvC, PH, BA; data curation: SH, RCK, DNP; formal analysis: SH, KS, PH; funding acquisition: SG, RvC, PH, BA; investigation: SH, RCK, DNP, LC; methodology: RCK, KS, SM, LC, SG, JvI, RvC, PH, BA; project administration: SH, RCK, DNP, LC, SDPKS; resources: DNP, LC, SDPKS; supervision: SH, RCK, DNP, KS, SM, LC, JvI, SG, RvC, PH, BA; validation: SH, RCK; visualisation: SH; writing (original draft): SH; writing (review and editing): SH, RCK, DNP, KS, SM, LC, SDPKS, JvI, RvC, PH, BA. All authors have read and agreed on the published version of the manuscript.

